# Can a Large Language Model Replace Human Reviewers in Grading Online Patient Education? A Validation Study Using GI Procedure Webpages

**DOI:** 10.64898/2026.11.27.26369159

**Authors:** Amogh Gowda, Anika Makol, Jasmine Baste, Fuad Yazdani, Jessica Sidrak, Kanzah Sarfaraz, Riya Sutariya, Osama Faridi, Juhyun Lee, Rhema Dadala, Ethan Shamsian, Mahinaz Mohsen, Joshua E. Pagán-Busigó, Vraj P. Shah, Kaveh Hajifathalian

## Abstract

**Background:** Patients increasingly learn about gastrointestinal (GI) procedures online, but much of that material is difficult to read and of uneven quality. Grading it with validated instruments such as DISCERN and the CDC Clear Communication Index (CCI) takes trained reviewers many hours and varies between reviewers, which limits large-scale or repeated audits. We tested whether a large language model (LLM) applying these instruments can match human reviewers.

**Methods:** We reanalyzed a published cross-sectional cohort of 213 patient-facing webpages on six GI procedures (colonoscopy, flexible sigmoidoscopy, EGD, ERCP, capsule endoscopy and esophageal manometry). Each page had been scored by hand for Flesch Reading Ease (FRE) and CCI, and independently by two reviewers for DISCERN. For the 150 pages whose text could be retrieved, an LLM (Claude Opus 5.5, Anthropic) scored DISCERN and all 20 CCI items. It followed a prespecified protocol and was blinded to the human scores. A random 40 pages were scored twice to measure test–retest reliability. Agreement was assessed with Spearman correlation (ρ), intraclass correlation (ICC) and Bland–Altman analysis. The prespecified reference standard was the mean of the two reviewers.

**Results:** The two reviewers agreed weakly on DISCERN (ρ = 0.37, 95% CI 0.22–0.51; single-rater ICC = 0.26). The LLM agreed with each reviewer more closely than the reviewers agreed with each other (ρ = 0.54 and 0.62). Averaged across the two reviewers, its correlation exceeded the reviewer-to-reviewer correlation by 0.21 (95% CI 0.09–0.33). Against the mean of the reviewers, the LLM reached ρ = 0.68 (0.56–0.78) and an absolute-agreement ICC of 0.53. It scored systematically lower (bias −5.9 points). Linear calibration on half the data lowered the held-out mean absolute error from 7.0 to 4.0 points. LLM test–retest reliability was near perfect (ICC = 0.97, 0.94–0.98); for context, the inter-reviewer ICC on the same pages was 0.30 (human test–retest was not measured). Agreement on the CCI was poor (ρ = 0.26), although procedure-level CCI rankings were largely preserved. Automated FRE correlated with manual FRE (ρ = 0.74) but read about 8 points easier.

**Conclusions:** An LLM applying DISCERN to GI patient-education webpages was highly self-consistent and agreed with each reviewer at least as well as the reviewers agreed with each other, but it required calibration for absolute scores. The text-only CCI did not reproduce human ratings. LLM-assisted grading could make continuous, large-scale audits of online patient education feasible, with human review reserved for design-dependent criteria.

## Introduction

The internet is now a primary source of medical information for patients preparing for procedures. Patient-education materials are recommended to be written at or below a sixth-grade reading level, [1,2] and nearly nine in ten U.S. adults have less than proficient health literacy.[3] Yet repeated audits across specialties show that online materials rarely meet these standards. In our recent cross-sectional study of 213 webpages for six common GI procedures, only 1% reached a sixth-grade reading level, only 25% met the CDC CCI benchmark of 90%, and DISCERN scores indicated only fair-to-good information quality.[4]

Audits like this depend on manual scoring with validated instruments. DISCERN rates the reliability and treatment-choice content of consumer health information with 16 items,[5] and the CCI is a 20-item checklist of evidence-based communication practices.[6] Both require trained reviewers, take considerable time per page, and are subject to rater disagreement. That makes it impractical to monitor large and changing bodies of web content, or to re-audit pages after revision.

Large language models (LLMs) can read and apply rubrics to text, which raises the possibility of automated grading. Early studies are mixed. Some report that LLM-generated DISCERN scores differ significantly from human scores,[7] while others report strong correlations with human means for educational videos.[8] Rule-based natural language processing has also been used to automate parts of reliability scoring.[9] Most prior work compares an LLM with a single human reference and does not ask the more relevant question: does an LLM agree with human reviewers as well as human reviewers agree with each other, and is it consistent with itself?

We therefore tested three increasingly sophisticated approaches against the manual ratings from our published GI cohort: automated readability formulas, interpretable feature-based machine learning, and an LLM rater. We compared LLM–human agreement directly with human–human agreement and measured LLM test–retest reliability.

## Methods

### Study design and data source

This is a secondary validation study of a previously reported cross-sectional cohort.[4]

#### Searches and eligibility

For six GI procedures (colonoscopy, flexible sigmoidoscopy, EGD, ERCP, capsule endoscopy and esophageal manometry), Google searches were run in incognito mode for “[procedure]” and “[procedure] what to expect.” The first 20 unique, English-language, text-based results for each search were screened. Pages were included if they were patient-facing and descriptive. Duplicates, advertisements, professional-only content and predominantly multimedia pages were excluded, leaving 213 eligible pages.

#### Manual scores

Readability was scored with Flesch Reading Ease (FRE; benchmark ≥ 80, approximately sixth grade)[10] and clarity with the CDC CCI (benchmark ≥ 90%).[6] Each page was scored for DISCERN independently by two reviewers. Reviewer pairs were assigned by search type: one pair scored all pages from the procedure-name searches and a second pair scored all pages from the “what to expect” searches. Readability and CCI were each scored by a single reviewer per page. One author of this study (A.G.) was a DISCERN reviewer for the “what to expect” pages in the original audit. The manual scores were finalized before this study began.

#### Data preparation

For this study, the scoring workbook was restructured to one row per page. DISCERN totals were recalculated from item scores using the standard 15-item total (Q1–15; range 15–75), with the overall rating (Q16) analyzed separately. CCI was calculated as the percentage of applicable items met, with Parts B–D treated as not applicable when left blank. We confirmed that the cleaned dataset closely reproduced the published results (Table 1).

**Table 1.** Reproduction of the published abstract from the cleaned dataset (abstract / reanalysis)

| **Procedure** | **n** | **Reading Ease, mean** | **CDC CCI, mean %** | **DISCERN, mean\*** |
|---|---|---|---|---|
| Flexible sigmoidoscopy | 36 / 36 | 53.3 / 53.3 | 84.4 / 83.1 | 54.9 / 54.9 |
| Capsule endoscopy | 38 / 38 | 48.1 / 48.1 | 80.9 / 79.2 | 53.7 / 53.7 |
| Colonoscopy | 37 / 37 | 49.4 / 49.4 | 78.4 / 77.6 | 54.7 / 54.7 |
| ERCP | 28 / 27 | 51.4 / 51.9 | 66.4 / 65.7 | 52.7 / 52.7 |
| EGD | 36 / 37 | 49.4 / 49.5 | 62.9 / 62.1 | 50.3 / 50.1 |
| Esophageal manometry | 38 / 38 | 44.7 / 44.7 | 62.4 / 62.4 | 51.1 / 51.1 |
| Overall: FRE ≥ 80 / CCI ≥ 90% | 213 / 213 | 1% / 0.9% | 25% / 24.9% | — |

\*Mean of two reviewers, using the workbook’s hand-entered sum column as in the abstract. Recalculated from item scores (Q1–15), procedure means are 48.4–52.6. ERCP n differs because one duplicate URL, counted twice in the abstract, was kept once. EGD n differs by one page; the original exclusion log was not available to identify it.

The study used only publicly available webpages and involved no human participants and no identifiable private information. It therefore does not meet the definition of human subjects research under 45 CFR 46.102, and institutional review board review was not required.

### Text retrieval

Page HTML was retrieved programmatically in November 2026, and main-body text was extracted with trafilatura.[11] Pages with fewer than 150 extracted words were treated as unavailable. Sixty-three of the 213 pages (30%) could not be retrieved, mostly because large health-system and publisher sites block automated access or because the page had moved. One additional page was recovered through a standard browser.

To test for selection bias, we compared manual scores between pages with and without retrievable text using Mann–Whitney U tests.

### Approach 1: automated readability

We computed FRE from extracted text with the textstat library and compared it with manual FRE.

### Approach 2: feature-based machine learning

For each page we computed 45 interpretable features:

- **Readability:** 10 measures (6 formula indices and 4 component measures such as sentence length and syllables per word).
- **Length and structure:** 7 features (word count, headings, list items, tables, images, links and PDF format).
- **Content cues:** 14 lexicons linked to DISCERN and CCI criteria, such as mentions of risks, benefits, alternatives, dates, sources, shared decision-making and promotional language, each entered as a count and as a presence flag.

Ridge regression and random forest models were evaluated with 5-fold cross-validation repeated 10 times, and performance is reported as the cross-validated Spearman correlation.

### Approach 3: LLM rater

#### Model and protocol

We used Claude Opus 5.5 (Anthropic; model identifier claude-opus-5-5). The full protocol (Supplementary File S1) was written before the full run and defines:

- all 16 DISCERN items, with anchoring guidance drawn from the DISCERN handbook;
- all 20 CCI items, with not-applicable rules for Parts B–D.

The protocol was revised once after a 30-page pilot, which showed that main-content extraction removed page footers where review dates and references usually appear. No human scores were used to tune the prompt.

#### Rating packet

Each page was presented as:

- the extracted main text in markdown, with headings and lists preserved; and
- a metadata block parsed from the full HTML, listing date statements, authorship or review lines, any references or resources section, and the number of images.

#### Blinded scoring

Pages were randomly assigned to batches of 10. Each batch was scored in a fresh, independent model session that had access only to the protocol and its assigned packets, with no access to human scores or other batches. Outputs were structured JSON.

#### Test–retest

A random sample of 40 pages was rescored in separate sessions with different batch composition.

### Statistical analysis

#### Reference standard

The mean of the two reviewers’ DISCERN totals, as in the original study.

#### Agreement measures

- Spearman ρ, to capture ranking agreement;
- ICC(2,1) for absolute agreement and ICC(3,1) for consistency;[12,13]
- Bland–Altman mean bias and 95% limits of agreement.

Because reviewer pairs differed between search types, we also report one-way random-effects ICC(1,1) and agreement within each reviewer-pair subgroup as a sensitivity analysis.

#### Human–human versus LLM–human comparison

We computed the difference between (a) the LLM’s correlation with each reviewer, averaged, and (b) the correlation between the two reviewers. Confidence intervals for this difference and for the other agreement statistics come from 2,000 bootstrap resamples of pages. Calibration ranges are 2.5th–97.5th percentiles across 500 random splits.

#### Calibration

We assessed linear and mean-shift calibration of LLM scores with 500 random 50/50 splits, fitting on one half and evaluating on the other.

#### CCI

CCI agreement was assessed as a continuous percentage and as benchmark attainment (≥ 90%, Cohen’s κ).

#### Procedure-level conclusions

To test whether LLM scores would reproduce the original study’s conclusions, we compared procedure-level means.

#### Software and reporting

Analyses used Python 3 (pandas, scipy, scikit-learn). Page-level scores, the LLM protocol, raw LLM outputs and all analysis code are provided as supplementary files. Reporting follows the TRIPOD-LLM guideline where applicable.[14]

## Results

### Cohort and data validation

The cleaned dataset closely reproduced the published abstract (Table 1):

- **Reading Ease:** procedure means of 44.7–53.3, with 0.9% of pages at FRE ≥ 80.
- **Clarity:** 24.9% of pages met CCI ≥ 90%.
- **Correlations:** FRE was correlated with CCI (ρ = 0.43; published 0.42) and, weakly, with DISCERN (ρ = 0.14, p = 0.04; published 0.14). CCI was correlated with DISCERN (ρ = 0.30; published 0.27).
- **Small differences:** procedure-level CCI means were up to 1.7 points lower than published, and procedure counts differed by one page for ERCP and EGD.

Procedure means for DISCERN in the abstract matched the workbook’s hand-entered sum column for five of six procedures (EGD 50.1 vs. 50.3, reflecting the one-page difference in n). Totals recalculated from item scores, which this study uses, were about 2 points lower (48.4–52.6 vs. 50.3–54.9), with the same pattern across procedures.

Text was available for 150 of 213 pages (70%). Pages with and without text did not differ in mean DISCERN (50.6 vs. 50.0, p = 0.53), CCI (72.4% vs. 70.7%, p = 0.49) or FRE (50.2 vs. 47.1, p = 0.11).

### Human–human agreement

In the full cohort (n = 213):

- **Single reviewer:** ICC(2,1) = 0.34, poor agreement.
- **Mean of two reviewers:** ICC(2,2) = 0.50, moderate.

In the 150-page analysis set:

- **DISCERN totals:** ρ = 0.37 (0.22–0.51) and ICC(2,1) = 0.26 (0.15–0.36).
- **Systematic difference:** reviewer 2 scored lower than reviewer 1 by a mean of 5.1 points (limits of agreement −15.0 to 25.2).
- **Sensitivity to reviewer pairs:** one-way ICC(1,1) was 0.29 in the full cohort and 0.20 in the analysis set. Reviewer–reviewer ρ was similar for procedure-name pages (0.36) and “what to expect” pages (0.39).
- **Item-level agreement** was low for most items (ρ < 0.26 for 13 of 15; the exceptions were date, Q5, and uncertainty, Q8). Disagreement was largest for sources (Q4), additional support (Q7), date (Q5) and quality of life (Q13).

### LLM–human agreement (DISCERN)

Pairwise results are shown in Table 2 and Figure 1.

**Table 2.** DISCERN agreement between raters (n = 150 pages; 95% bootstrap CIs)

| **Comparison** | **Spearman ρ** | **ICC(3,1) consistency** | **ICC(2,1) absolute** | **Mean difference (LoA)** |
|---|---|---|---|---|
| Reviewer 1 vs reviewer 2 | 0.37 (0.22–0.51) | 0.30 (0.19–0.41) | 0.26 (0.15–0.36) | +5.1 (−15.0 to 25.2) |
| LLM vs reviewer 1 | 0.54 (0.41–0.65) | 0.45 (0.34–0.56) | 0.29 (0.20–0.38) | −8.4 (−24.7 to 7.8) |
| LLM vs reviewer 2 | 0.62 (0.49–0.73) | 0.62 (0.48–0.72) | 0.59 (0.45–0.69) | −3.3 (−20.7 to 14.1) |
| LLM vs mean of reviewers | 0.68 (0.56–0.78) | 0.66 (0.54–0.76) | 0.53 (0.42–0.63) | −5.9 (−19.4 to 7.6) |
| LLM run 1 vs run 2 (n = 40) | 0.96 (0.88–0.98) | — | 0.97 (0.94–0.98) | mean absolute difference 2.1 |

LoA, Bland–Altman 95% limits of agreement.

**Figure 1.**
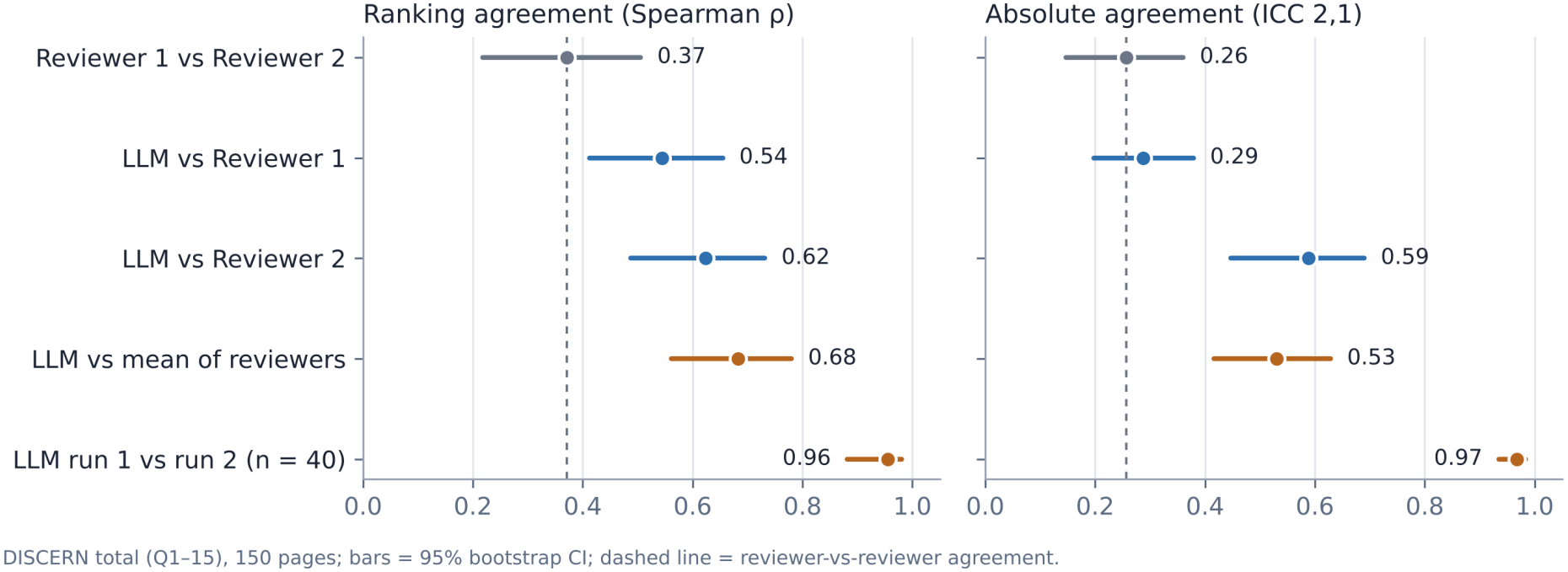
Agreement on DISCERN totals (Q1–15) between human reviewers, the LLM and repeated LLM runs. Left: ranking agreement (Spearman ρ). Right: absolute agreement (ICC 2,1). Bars show 95% bootstrap confidence intervals, and the dashed line marks reviewer-to-reviewer agreement. n = 150 pages; test–retest n = 40.

#### Ranking agreement

The LLM’s ranking agreement with each reviewer (ρ = 0.54 with reviewer 1, 0.62 with reviewer 2) exceeded the agreement between the reviewers (ρ = 0.37). The average LLM–reviewer correlation exceeded the reviewer–reviewer correlation by 0.21 (95% CI 0.09– 0.33), and the corresponding difference in consistency ICC was 0.23 (0.13–0.33).

**Against the reference standard** (mean of reviewers)

- ρ = 0.68 (0.56–0.78);
- consistency ICC = 0.66 (0.54–0.76);
- absolute-agreement ICC = 0.53 (0.42–0.63) (Figure 2).

**Figure 2.**
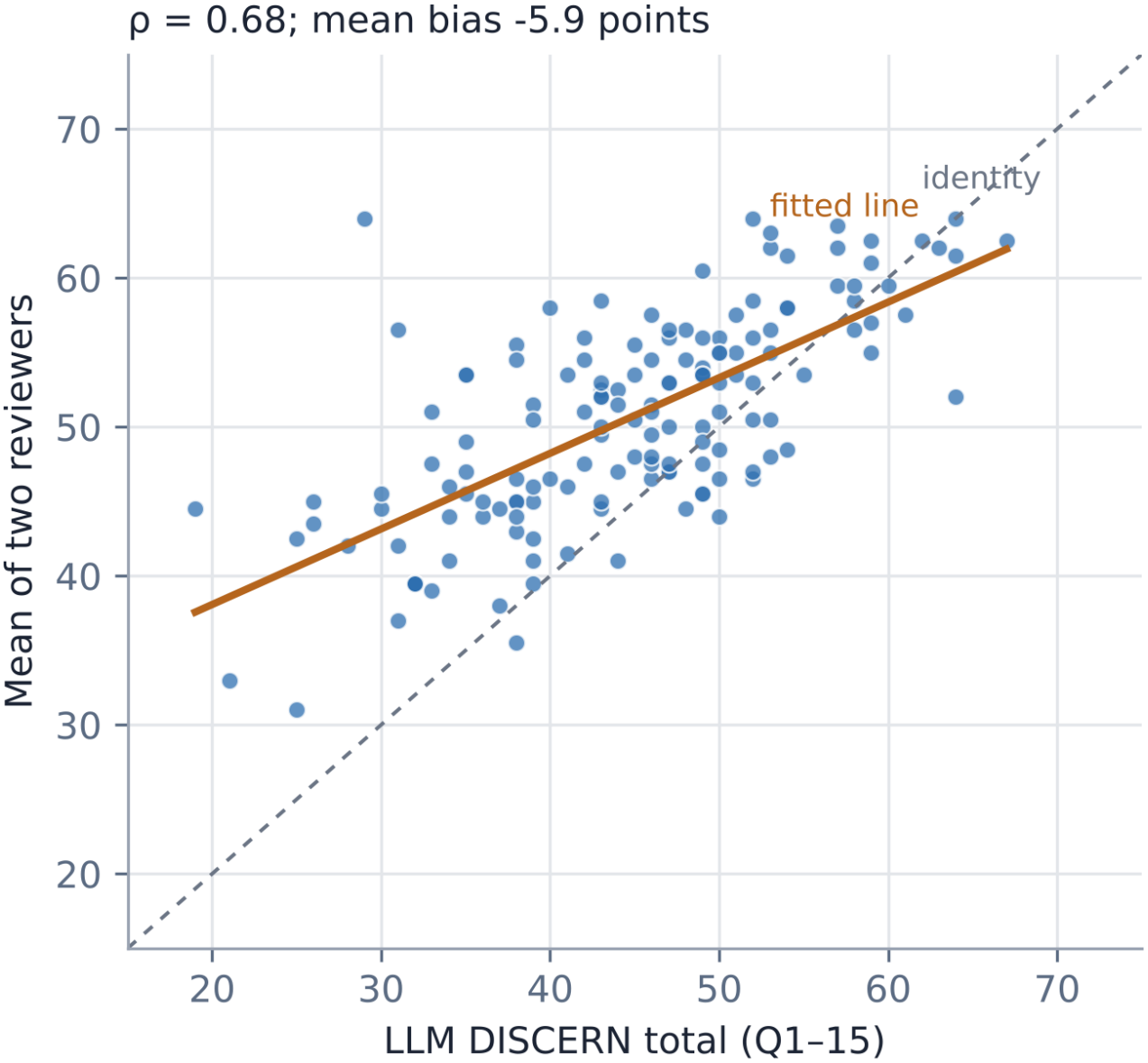
LLM DISCERN totals compared with the mean of two reviewers for 150 webpages. The dashed line shows identity and the solid line the fitted linear relationship.

#### Systematic bias

The LLM scored lower than the reviewers’ mean by 5.9 points on average (limits of agreement −19.4 to 7.6). It was closer in level to reviewer 2 (bias −3.3; ICC 0.59) than to reviewer 1 (bias −8.4; ICC 0.29).

#### Calibration

In split-sample calibration (Table 3), a linear correction fitted on half the pages lowered the held-out mean absolute error from 7.0 (6.1–7.8) to 4.0 (3.5–4.5) points and raised the absolute-agreement ICC from 0.53 to 0.64 (0.54–0.72).

**Table 3.** Split-sample calibration of LLM DISCERN scores against the mean of reviewers (500 random 50/50 splits; held-out halves)

| **Method** | **Mean absolute error (95% range)** | **Bias** | **ICC(2,1)** |
|---|---|---|---|
| Uncalibrated | 7.0 (6.1–7.8) | −5.8 | 0.53 (0.42–0.64) |
| Mean shift | 5.2 (4.5–5.9) | +0.1 | 0.66 (0.55–0.75) |
| Linear | 4.0 (3.5–4.5) | +0.1 | 0.64 (0.54–0.72) |

Ranges are 2.5th–97.5th percentiles across splits. Uncalibrated values are averaged over held-out halves and differ slightly from the full-sample estimates in Table 2 (bias −5.9; ICC 0.53, 0.42–0.63).

#### Item level

LLM–human agreement was highest for:

- whether alternatives are mentioned (Q14, ρ = 0.70);
- sources (Q4, 0.67);
- risks (Q11, 0.66).

It was lowest for:

- clarity of aims (Q1, 0.12), where both reviewers gave near-maximal scores to almost every page;
- quality of life (Q13, 0.14).

The LLM’s advantage held within each reviewer-pair subgroup. For procedure-name pages (n = 79), LLM–reviewer ρ was 0.59 and 0.68 against reviewer–reviewer ρ of 0.36. For “what to expect” pages (n = 71), it was 0.56 and 0.43 against 0.39.

For 14 of 15 items, the LLM’s item-level correlation with the reviewers’ mean exceeded the reviewer–reviewer correlation; the exception was the date item (Q5: 0.48 vs. 0.51). This comparison partly favors the LLM, because a mean of two reviewers is less noisy than a single reviewer.

### Consistency of the LLM

In 40 pages scored twice in independent sessions (Figure 1):

- **DISCERN totals:** ICC(2,1) = 0.97 (0.94–0.98), ρ = 0.96, mean absolute difference 2.1 points.
- **CCI:** ICC(2,1) = 0.92 (0.85–0.95), mean absolute difference 4.9 percentage points.
- **Human comparison:** on the same 40 pages, the two reviewers agreed with ICC = 0.30 and a mean absolute difference of 9.7 points.

### Clear Communication Index

LLM and manual CCI percentages correlated weakly (ρ = 0.26, 0.10–0.40; ICC = 0.33). The LLM’s mean CCI was similar to the reviewers’ (75.3% vs. 72.4%), but it compressed differences between pages. It identified fewer pages as meeting the 90% benchmark (13.3% vs. 25.3%), and agreement on benchmark attainment was negligible (κ = 0.08).

At the procedure level, the LLM largely preserved the ordering of mean CCI (ρ = 0.89 across six procedures; two adjacent pairs swapped; Figure 3). It reproduced the finding that no procedure reached the benchmark on average, but it narrowed the gap between the highest-scoring procedures (flexible sigmoidoscopy, colonoscopy, capsule endoscopy) and the lowest (EGD, esophageal manometry). Procedure-level DISCERN rankings were moderately preserved (ρ = 0.71; six procedures, not statistically significant).

**Figure 3.**
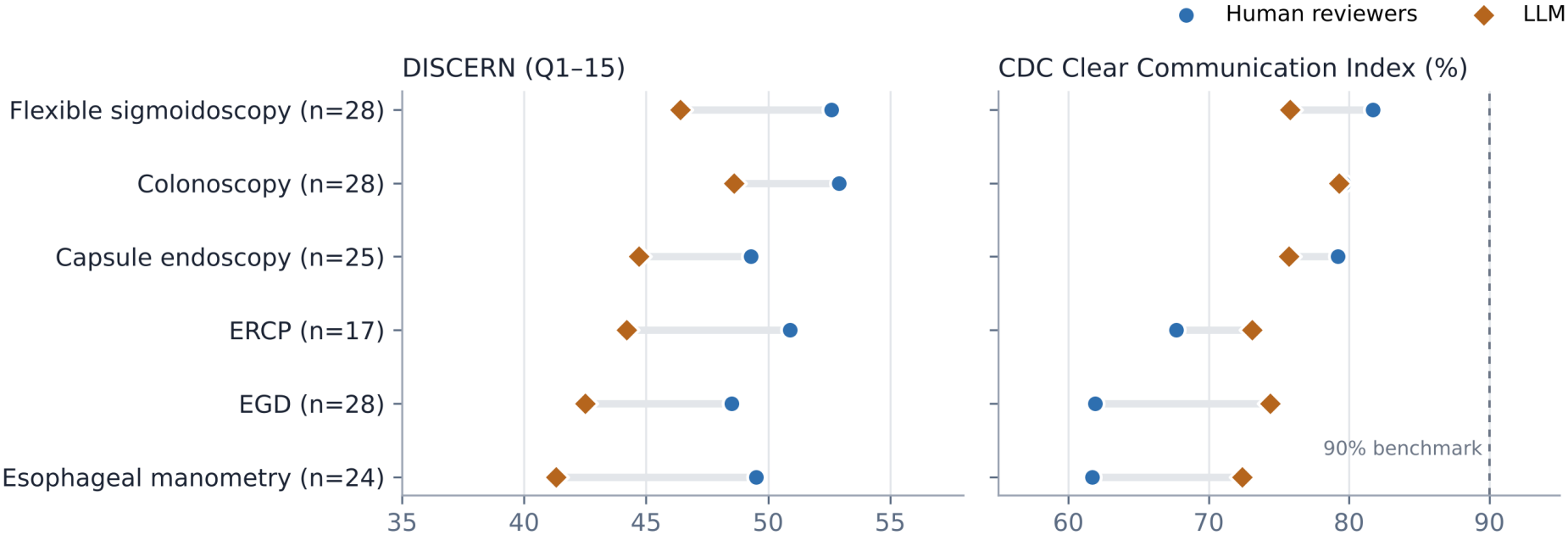
Procedure-level mean DISCERN (left) and CDC Clear Communication Index (right) from human reviewers and the LLM. The dashed line marks the CDC 90% benchmark.

### Readability and feature-based models

#### Readability

Automated FRE correlated with manual FRE (ρ = 0.74, 0.63–0.82) but was higher on average (58.2 vs. 50.2), and it classified 4% of pages as meeting the sixth-grade benchmark compared with 0% by manual scoring in this subset. A cross-validated model using all 45 text features (including automated readability indices) predicted manual FRE with ρ = 0.78.

**Feature-based models** (n = 149) predicted:

- the reviewers’ mean DISCERN with ρ = 0.62 (random forest);
- CCI with ρ = 0.50;
- reviewer 1’s DISCERN with ρ = 0.43 and reviewer 2’s with ρ = 0.60.

Higher-scoring pages tended to be longer, have more headings, use fewer difficult words and mention risks, whereas promotional language (“book an appointment”) was associated with lower scores.

## Discussion

In this validation study built on a published audit of GI procedure webpages, an LLM applying the DISCERN instrument:

- ranked pages in closer agreement with each human reviewer than the reviewers agreed with each other;
- was nearly perfectly self-consistent across independent runs.

It was not a drop-in replacement. Its scores were systematically lower and required calibration to match the human scale. It did not reproduce page-level CDC CCI ratings.

### Human reliability as the benchmark

Inter-rater reliability for DISCERN in our cohort was poor for single reviewers and only moderate for the averaged score. This is consistent with the known subjectivity of several DISCERN items and reinforces the original study’s decision to average reviewers. It also reframes the evaluation of automated tools. Expecting an LLM to match a single reviewer closely is unrealistic when two trained reviewers do not. The more meaningful benchmark is whether the LLM agrees with humans at least as well as humans agree with each other, and in this dataset it did. The low inter-reviewer ICC (0.26–0.30) indicates that a substantial share of the variability in manual DISCERN scores reflects differences between raters, and the LLM did not add comparable run-to-run variability. Human test–retest reliability was not measured, so the LLM’s self-consistency should not be read as a direct comparison with human self-consistency, and part of its stability may reflect the fixed text input.

### Systematic bias and calibration

The LLM applied several DISCERN criteria more strictly than the reviewers, particularly relevance (Q3), achievement of aims (Q2), date (Q5), benefits (Q10) and risks (Q11), and it was more lenient on quality of life (Q13). This mirrors reports that LLM and human DISCERN scores can differ in level even when they correlate.[7,8] Because the bias was systematic, a simple linear calibration trained on a modest sample of human-scored pages reduced error to about 4 points, smaller than the typical distance between the two reviewers. For audits that compare pages, procedures or time points, rankings may matter more than absolute values. Uncalibrated scores may suffice for that purpose, whereas benchmark-based reporting would require calibration.

### Why the CCI was harder

Several CCI items concern visual design, such as emphasis with visual cues and supporting visuals. A text-only packet cannot fully convey these, and human reviewers viewed the rendered page. The LLM also rated many pages as meeting core items (one main message, a call to action), which compressed scores toward the middle. Notably, human CCI correlated more strongly with readability (ρ = 0.35) than LLM CCI did (ρ = 0.15). This suggests that reviewers’ CCI judgments partly reflected overall ease of reading. Multimodal models given page screenshots may close this gap, and this is a natural next step.

### Practical implications

The original audit concluded that improving GI procedure materials is a clear and actionable opportunity.[4] Acting on that at scale requires repeated measurement: scoring new pages, re-scoring revised pages, and tracking quality over time. A calibrated LLM rater, combined with automated readability scoring, could perform the bulk of this work consistently and at low marginal cost. Human review would then be reserved for design-dependent criteria, borderline pages and periodic recalibration.

### Limitations

- **Missing text**. Text could not be retrieved for 30% of pages, mostly from large institutional sites that block automated access, although human scores did not differ significantly between pages with and without retrievable text.
- **Timing**. Pages were retrieved about a year after manual scoring, so some content may have changed. This would bias agreement downward.
- **Single model**. We evaluated one LLM through an interactive agent workflow in independent sessions, not a fixed-temperature API. Our test–retest results suggest high stability, but other models, versions and prompts may perform differently.
- **Reference quality**. The reference standard was itself only moderately reliable, which limits the maximum attainable agreement.
- **Scope**. The cohort covers English-language webpages for six GI procedures, and generalizability to other specialties, languages and formats is unknown.
- **Shared design team**. The protocol was prespecified, but the same team designed the pilot and the full study, and one author was among the original DISCERN reviewers. The LLM was blinded to all human scores.
- **Reviewer pairs**. Different reviewer pairs scored the two search types, so reviewer 1 and reviewer 2 are not the same individuals across all pages. Results were consistent within each subgroup.

## Conclusions

An LLM can apply DISCERN to online GI patient-education materials with near-perfect self-consistency and with agreement at least comparable to inter-reviewer agreement, although its scores require calibration. Text-only LLM rating does not yet reproduce the CDC Clear Communication Index. These findings support LLM-assisted, human-calibrated pipelines for large-scale, repeated audits of online patient education.

## Supporting information

Supplementary File S1: LLM rating protocol

Supplementary File S2: Page-level data

Supplementary File S3: Analysis code and LLM outputs

## Data Availability

All data produced in the present study are included in the supplementary files: page-level manual and LLM scores with URLs (Supplementary File S2), and the LLM rating protocol, raw LLM outputs and all analysis code (Supplementary Files S1 and S3). Webpage text is not redistributed because of copyright but is retrievable from the listed URLs.

## Declarations

### Use of AI tools

The LLM evaluated in this study (Claude, Anthropic) served as the index rater. Claude was also used to assist with data cleaning, analysis code and drafting of this manuscript. All analyses were reviewed, and the authors take full responsibility for the content.

### Ethics

This study analyzed publicly available webpages and involved no human participants and no identifiable private information. It does not meet the definition of human subjects research under 45 CFR 46.102, and institutional review board review was not required.

### Data and code availability

Supplementary File S1 contains the LLM rating protocol. Supplementary File S2 contains de-identified page-level data: URLs, manual scores and LLM scores. Supplementary File S3 contains the raw LLM outputs and all analysis code. Webpage text is not redistributed because of copyright, but every page can be retrieved from its listed URL.

### Author contributions

A.G.: conceptualization, methodology, software, formal analysis, investigation, data curation, visualization, writing (original draft). A.M., J.B., F.Y., J.S., K.S., R.S., O.F., J.L., R.D., E.S., M.M., J.E.P.-B. and V.P.S.: investigation (data collection and manual scoring for the original audit) and writing (review and editing). K.H.: supervision and writing (review and editing). All authors approved the final manuscript.

## Acknowledgments

We thank the Rutgers New Jersey Medical School Distinction in Artificial Intelligence in Medicine program for its support of this work.

## References

1. Weiss BD. Health Literacy and Patient Safety: Help Patients Understand. Manual for Clinicians. 2nd ed. American Medical Association Foundation; 2007.

2. National Cancer Institute. Clear & Simple: Developing Effective Print Materials for Low-Literate Readers. NIH Publication No. 95-3594. National Institutes of Health; 1994.

3. Kutner M, Greenberg E, Jin Y, Paulsen C. The Health Literacy of America’s Adults: Results From the 2003 National Assessment of Adult Literacy (NCES 2006-483). U.S. Department of Education, National Center for Education Statistics; 2006.

4. Makol A, Baste J, Yazdani F, Sidrak J, Sarfaraz K, Sutariya R, Faridi O, Gowda A, Lee J, Dadala R, Shamsian E, Mohsen M, Pagán-Busigó JE, Shah VP, Hajifathalian K. Su1017 Too hard to digest: patient education webpages for GI procedures fail basic health literacy standards abstract. Gastroenterology. 2026;170:S-2364–S-2365. doi:10.1016/S0016-5085(26)05592-7

5. Charnock D, Shepperd S, Needham G, Gann R. DISCERN: an instrument for judging the quality of written consumer health information on treatment choices. J Epidemiol Community Health. 1999;53(2):105–105.

6. Baur C, Prue C. The CDC Clear Communication Index is a new evidence-based tool to prepare and review health information. Health Promot Pract. 2014;15(5):629–629.

7. Golan R, Ripps SJ, Reddy R, et al. ChatGPT’s ability to assess quality and readability of online medical information: evidence from a cross-sectional study. Cureus. 2023;15(7):e42214. doi:10.7759/cureus.42214

8. Taskin K, Yilmaz Ak H. Artificial intelligence vs. human evaluation of anesthesia education videos: a comparative analysis using validated quality scales. Front Med. 2026;13:1752664. doi:10.3389/fmed.2026.1752664

9. Winograd J, Kim A, Venishetty N, et al. MedReadr: development and evaluation of an in-browser, rule-based natural language processing algorithm to estimate the reliability of consumer health articles. Biomed Hub. 2025;10(1):162. doi:10.1159/000548163

10. Flesch R. A new readability yardstick. J Appl Psychol. 1948;32(3):221–221.

11. Barbaresi A. Trafilatura: a web scraping library and command-line tool for text discovery and extraction. In: Proceedings of ACL-IJCNLP 2021: System Demonstrations. 2021:122–131.

12. Shrout PE, Fleiss JL. Intraclass correlations: uses in assessing rater reliability. Psychol Bull. 1979;86(2):420–420.

13. Koo TK, Li MY. A guideline of selecting and reporting intraclass correlation coefficients for reliability research. J Chiropr Med. 2016;15(2):155–155.

14. Gallifant J, Afshar M, Ameen S, et al. The TRIPOD-LLM reporting guideline for studies using large language models. Nat Med. 2025;31:60–69.

