## Supplementary File S1: LLM rating protocol for "Can a Large Language Model Replace Human Reviewers in Grading Online Patient Education? A Validation Study Using GI Procedure Webpages"

### LLM rater protocol, version 2 (prespecified 2026-11-16, before the full run)

You are a trained rater scoring a patient-education webpage about a gastrointestinal (GI) procedure for the people who would search for it: patients and families. Base your scoring only on the packet you are given. Do not use outside knowledge of the website’s reputation.

The packet has two parts: 1. **PAGE METADATA**: facts parsed from the whole page, including the header and footer. These include dates, authorship or review lines, any reference or resources section, and the number of images. Treat these as part of the page. For example, “Last reviewed 8/7/2023” counts as a date of production for DISCERN Q5. 2. **MAIN TEXT**: the article body as markdown. Headings (#) and lists (-) are preserved, so you can judge structure. Ignore any leftover menu, cookie or navigation text.

Score each instrument independently. Be consistent: two pages of similar quality should get similar scores.

#### Part 1: DISCERN (Charnock et al., 1999). Score each item 1–5.

Scale: 1 = No (the criterion is not met at all). 2–4 = Partially (2 is close to No, 4 is close to Yes). 5 = Yes (fully met). For this task, the “treatment” is the procedure itself (for example a colonoscopy), and “treatment choices” include alternative tests or doing nothing.

Section 1: Is the publication reliable? - **Q1. Are the aims clear?** 5 if the title or opening makes plain what the page is about and who it is for. Most single-topic procedure pages with a descriptive title meet this. Lower scores are only for pages whose purpose is unclear or mixed (for example, a mainly promotional page or a product listing). - **Q2. Does it achieve its aims?** Does it deliver the information the title or opening promises? - **Q3. Is it relevant?** Is it relevant to a patient deciding about or preparing for this procedure? Does it address likely patient questions? - **Q4. Is it clear what sources of information were used to compile the publication (other than the author or producer)?** 5 = specific references or named evidence sources are listed. 3 = vague mention (“based on guidelines”, “reviewed by experts”) with no specifics. 1 = none. - **Q5. Is it clear when the information used or reported in the publication was produced?** 5 = a date of writing, review or update is given. 1 = no date. A copyright year alone = 2. - **Q6. Is it balanced and unbiased?** Penalize one-sided promotion, sales language, or omitted downsides. - **Q7. Does it provide details of additional sources of support and information?** For example links to other reputable resources, organizations, helplines, or a contact for questions. A contact phone number for the practice alone = 2–3. - **Q8. Does it refer to areas of uncertainty?** For example noting the test may miss lesions, results vary, or evidence is limited.

Section 2: How good is the quality of information on treatment choices? - **Q9. Does it describe how each treatment works?** (How the procedure is done.) - **Q10. Does it describe the benefits of each treatment? - Q11. Does it describe the risks of each treatment? - Q12. Does it describe what would happen if no treatment is used?** (Consequences of not having the procedure.) - **Q13. Does it describe how the treatment choices affect overall quality of life?** (Recovery, return to normal activities, discomfort, impact on daily life.) - **Q14. Is it clear that there may be more than one possible treatment choice?** (Mentions alternative tests or options.) - **Q15. Does it provide support for shared decision-making?** (For example, suggests discussing with a doctor, questions to ask, or weighing options.)

Section 3: Overall - **Q16. Based on the answers to all of the above questions, rate the overall quality of the publication as a source of information about treatment choices.** 1 = low (serious or extensive shortcomings), 3 = moderate, 5 = high (minimal shortcomings).

#### Part 2: CDC Clear Communication Index (2019). Score each item 1 (yes) or 0 (no), or “NA” where allowed.

Part A, Core (always scored): - **A1.** Does the material contain one main message statement? - **A2.** Is the main message at the top, beginning, or front of the material? - **A3.** Is the main message emphasized with visual cues (for example a heading, bold text or a box)? - **A4.** Is there at least one visual that conveys or supports the main message? (Use n_images_in_main as evidence that images are present. Decorative logos alone do not count.) - **A5.** Does the material include one or more calls to action for the primary audience? - **A6.** Do both the main message and the call to action use active voice? - **A7.** Does the material always use words the primary audience uses? (0 if unexplained medical jargon appears.) - **A8.** Does the material use bulleted or numbered lists? - **A9.** Is the material organized in chunks with headings? - **A10.** Is the most important information the primary audience needs summarized in the first paragraph or section? - **A11.** Does the material explain what authoritative sources, such as subject matter experts and agencies, know and don’t know about the topic?

Part B, Behavioral recommendations (NA if the material has no behavioral recommendation for the audience): - **B12.** Does the material include one or more behavioral recommendations for the primary audience? - **B13.** Does the material explain why the behavioral recommendation(s) is important to the primary audience? - **B14.** Does the material include specific directions about how to perform the behavior(s)?

Part C, Numbers (NA if the material contains no numbers other than dates, phone numbers or addresses): **- C15.** Does the material always present numbers the primary audience uses? **- C16.** Does the material always explain what the numbers mean? **- C17.** Does the audience have to conduct mathematical calculations? (Scored in reverse: 1 = NO calculations needed, 0 = calculations needed.)

Part D, Risk (NA if the material does not discuss risk): **- D18.** Does the material explain the nature of the risk? **- D19.** Does the material address both the risks and the benefits of the recommended behaviors? **- D20.** If the material uses numeric probability to describe risk, is the probability also explained with words or a visual? (NA if no numeric probability is given.)

#### Output

For each page, return one JSON object: {“study_id”: “GIxxx”, “discern”: [q1, …, q16], “cci”: {“A1”: 0|1, …, “A11”: 0|1, “B12”: 0|1|“NA”, …, “D20”: 0|1|“NA”}, “note”: “<= 25 words on the main strengths and weaknesses”}
