## Supplementary File S3: Analysis code and LLM outputs for "Can a Large Language Model Replace Human Reviewers in Grading Online Patient Education? A Validation Study Using GI Procedure Webpages": README.md

# Supplementary File S3: code and raw LLM outputs

- `src/`: analysis code. Run order: `parse_gold.py` → `cohort.py` → `reproduce_abstract.py` → `scrape.py` → `features.py` / `model_cv.py` → `prepare_llm_inputs.py` → (LLM rating per `llm_outputs/PROTOCOL.md`) → `final_analysis.py` → `figures.py` → `sensitivity_rater_pairs.py`.
- `llm_outputs/`: the prespecified rating protocol, the random batch assignment, and the raw JSON outputs from 15 primary sessions (`out/`) and 4 retest sessions (`out_retest/`).
- `results/`: summary statistics and agreement tables reported in the manuscript.

The original scoring workbook and the retrieved webpage text are not included. The workbook contains reviewer-identifying information, and the webpage text is third-party copyrighted content. Page-level scores are in Supplementary File S2, and every page can be retrieved from its URL.
