## Supplementary File S3: Analysis code and LLM outputs for "Can a Large Language Model Replace Human Reviewers in Grading Online Patient Education? A Validation Study Using GI Procedure Webpages": S2_DataDictionary.md

# Supplementary File S2: data dictionary

The file has one row per webpage in the 213-page DDW 2026 cohort.

| Column | Meaning |
|---|---|
| study_id | Page identifier used throughout the study |
| search_query, search_type | Google search term that returned the page, and its search type |
| url | Page address as captured in the original audit |
| manual_flesch_reading_ease, manual_fk_grade | Readability scored manually in the original audit |
| cci_part_a … cci_part_d, cci_pct | CDC Clear Communication Index part scores; percentage of applicable items met |
| discern_reviewerA_q1–q16, discern_reviewerB_q1–q16 | DISCERN item scores (1–5) from the two independent reviewers. Reviewer identities are withheld, and reviewer pairs differed by search type. |
| discern_reviewer*_total_q1_15, discern_reviewers_mean_q1_15 | DISCERN totals (Q1–15) and the mean of the two reviewers (the reference standard) |
| llm_discern_total_q1_15, llm_discern_q16, llm_q1–q15 | DISCERN scores from the LLM rater (Claude Opus 5.5, protocol in S1) |
| llm_cci_A1 … llm_cci_D20, llm_cci_pct | CDC CCI item scores from the LLM rater (1/0/NA) and percentage met |
| automated_flesch_reading_ease | Reading Ease computed from the retrieved page text |
| text_retrieved_and_llm_scored | True if page text could be retrieved (150 of 213 pages) |
