## Supplementary File S3: Analysis code and LLM outputs for "Can a Large Language Model Replace Human Reviewers in Grading Online Patient Education? A Validation Study Using GI Procedure Webpages": baseline_readability.py

```
"""Thin-slice baseline: automated Flesch-Kincaid on scraped text vs. manual (goodcalculators) scores."""
import pandas as pd, textstat, os
from scipy.stats import spearmanr, pearsonr
m = pd.read_csv("data/gold_rater1.csv"); log = pd.read_csv("data/pages/scrape_log.csv")
d = m.merge(log[["study_id", "n_words"]], on="study_id")
d = d[(d.n_words >= 150) & d.fkgl.notna() & d.in_published_cohort].copy()
def feats(sid):
    t = open(f"data/pages/text/{sid}.txt").read()
    return pd.Series({"auto_fkgl": textstat.flesch_kincaid_grade(t), "auto_fres": textstat.flesch_reading_ease(t)})
d = d.join(d.study_id.apply(feats))
rows = []
for man, auto in [("fkgl", "auto_fkgl"), ("fres", "auto_fres")]:
    rows.append({"metric": man, "n": len(d), "spearman": spearmanr(d[man], d[auto])[0],
                 "pearson": pearsonr(d[man], d[auto])[0], "mean_manual": d[man].mean(),
                 "mean_auto": d[auto].mean(), "mean_abs_diff": (d[man] - d[auto]).abs().mean()})
res = pd.DataFrame(rows).round(3); print(res.to_string(index=False))
res.to_csv("results/baseline_readability.csv", index=False)
d[["study_id", "procedure_query", "url", "n_words", "fkgl", "auto_fkgl", "fres", "auto_fres"]].to_csv("results/baseline_readability_by_page.csv", index=False)
```
