## Supplementary File S3: Analysis code and LLM outputs for "Can a Large Language Model Replace Human Reviewers in Grading Online Patient Education? A Validation Study Using GI Procedure Webpages": cohort.py

```
"""Flag the 213-page cohort reported in the accepted DDW 2026 abstract.
Six procedures (EUS and endoscopic gastroplasty excluded); pages with FK, CDC CCI and both raters' DISCERN
scores; one duplicate URL (GI106/GI116) kept once. Reproduces n = 213."""
import pandas as pd
SIX = ["esophagogastroduodenoscopy", "egd what to expect", "esophageal manometry", "esophageal manometry what to expect",
       "endoscopic retrograde cholangiopancreatography", "ercp what to expect", "colonoscopy", "colonoscopy what to expect",
       "flexible sigmoidoscopy", "flexible sigmoidoscopy what to expect", "capsule endoscopy", "capsule endoscopy what to expect"]
m = pd.read_csv("data/gold_rater1.csv"); r = pd.read_csv("data/gold_rater2.csv")
ok = m.procedure_query.isin(SIX) & m.fres.notna() & m.cci_pct.notna() & m.discern_total.notna() & r.discern_total.notna()
ok &= ~(m.url.duplicated() & m.dup_url)
m["in_published_cohort"] = ok; r["in_published_cohort"] = ok.values
m.to_csv("data/gold_rater1.csv", index=False); r.to_csv("data/gold_rater2.csv", index=False)
print("published cohort:", ok.sum())
```
