## Supplementary File S3: Analysis code and LLM outputs for "Can a Large Language Model Replace Human Reviewers in Grading Online Patient Education? A Validation Study Using GI Procedure Webpages": features.py

```
"""Interpretable text features for readability, clarity and DISCERN-relevant content."""
import re, os, sys
import pandas as pd, numpy as np, textstat
from bs4 import BeautifulSoup

LEX = {  # DISCERN/CCI-relevant cue lexicons (counts per 1,000 words)
    "risk": r"\b(risks?|complications?|side effects?|bleeding|perforation|infection|pancreatitis|adverse)\b",
    "benefit": r"\b(benefits?|advantages?|helps? (?:to )?(?:find|detect|diagnos|treat)|allows? (?:your )?doctor)\b",
    "alternative": r"\b(alternatives?|other (?:tests|options|procedures)|instead of|versus|vs\.?|ct scan|x-ray|barium|virtual colonoscopy|stool test|fit test|cologuard)\b",
    "no_treatment": r"\b(if (?:you|it is) (?:don.t|not|left) (?:have|treated|untreated)|without (?:the )?(?:test|procedure|treatment)|untreated)\b",
    "qol": r"\b(quality of life|daily activities|return to (?:work|normal)|back to (?:work|normal)|discomfort|recovery)\b",
    "shared_dm": r"\b(talk (?:to|with) your (?:doctor|provider|healthcare)|ask your (?:doctor|provider)|questions? to ask|discuss|decide|decision)\b",
    "uncertainty": r"\b(uncertain|unclear|may not|might not|not always|rare(?:ly)?|in some cases|research|studies (?:show|suggest)|evidence)\b",
    "sources": r"\b(references?|sources?|citations?|doi|pubmed|et al\.?|journal|guidelines?|reviewed by|medically reviewed)\b",
    "date": r"\b(last (?:reviewed|updated|modified)|reviewed on|updated on|published|copyright|©)\b|\b(19|20)\d{2}\b",
    "support": r"\b(for more information|learn more|resources?|support groups?|foundation|association|helpline|hotline|medlineplus|nih)\b",
    "promo": r"\b(schedule (?:an |your )?appointment|book (?:an |now)|request an appointment|call (?:us|today)|our (?:team|doctors|physicians|center|practice)|contact us|locations?)\b",
    "jargon": r"\b(\w+(?:oscopy|ectomy|itis|ology|ostomy|graphy|ation))\b",
    "second_person": r"\b(you|your)\b",
    "action": r"\b(should|must|need to|do not|don.t|avoid|stop|take|drink|eat|arrive|bring)\b",
}

def html_struct(path):
    if not os.path.exists(path): return {}
    s = BeautifulSoup(open(path, errors="ignore").read(), "html.parser")
    main = s.find("main") or s.find("article") or s.body or s
    return {"n_headings": len(main.find_all(["h2", "h3", "h4"])), "n_list_items": len(main.find_all("li")),
            "n_tables": len(main.find_all("table")), "n_images": len(main.find_all("img")),
            "n_links": len(main.find_all("a"))}

def feats(sid, root="data/pages"):
    t = open(f"{root}/text/{sid}.txt", errors="ignore").read()
    w = max(len(t.split()), 1); low = t.lower()
    f = {"study_id": sid, "n_words": w,
         "fkgl": textstat.flesch_kincaid_grade(t), "fres": textstat.flesch_reading_ease(t),
         "smog": textstat.smog_index(t), "gunning_fog": textstat.gunning_fog(t),
         "coleman_liau": textstat.coleman_liau_index(t), "dale_chall": textstat.dale_chall_readability_score(t),
         "pct_difficult_words": 100 * textstat.difficult_words(t) / w,
         "avg_sentence_len": textstat.avg_sentence_length(t),
         "avg_syll_per_word": textstat.avg_syllables_per_word(t),
         "pct_polysyllabic": 100 * textstat.polysyllabcount(t) / w,
         "is_pdf": int(os.path.exists(f"{root}/raw/{sid}.pdf"))}
    for k, rx in LEX.items():
        f[f"lex_{k}"] = 1000 * len(re.findall(rx, low)) / w
        f[f"has_{k}"] = int(bool(re.search(rx, low)))
    f.update(html_struct(f"{root}/raw/{sid}.html"))
    return f

if __name__ == "__main__":
    log = pd.read_csv("data/pages/scrape_log.csv")
    ids = log.loc[log.n_words >= 150, "study_id"]
    F = pd.DataFrame([feats(s) for s in ids]).fillna(0)
    F.to_csv("data/features.csv", index=False); print(F.shape)
```
