## Supplementary File S3: Analysis code and LLM outputs for "Can a Large Language Model Replace Human Reviewers in Grading Online Patient Education? A Validation Study Using GI Procedure Webpages": figures.py

```
"""Manuscript figures (300 dpi PNG + SVG) in results/final/figures/."""
import json, os, glob
import numpy as np, pandas as pd, matplotlib
matplotlib.use("Agg"); import matplotlib.pyplot as plt
from scipy.stats import spearmanr
import importlib.util
spec = importlib.util.spec_from_file_location("fa_icc", "src/final_analysis.py")
OUT = "results/final/figures"; os.makedirs(OUT, exist_ok=True)
BLUE, ORANGE, GRAY, INK, MUTED, GRID = "#2E6FB0", "#B5651D", "#6B7585", "#1B2333", "#5B6B82", "#E3E6EA"
plt.rcParams.update({"font.family": "DejaVu Sans", "font.size": 10, "axes.edgecolor": "#9AA3B2", "axes.labelcolor": INK,
                     "xtick.color": MUTED, "ytick.color": MUTED, "axes.spines.top": False, "axes.spines.right": False})
d = pd.read_csv("results/final/analysis_table_final.csv")
pw = pd.read_csv("results/final/discern_pairwise_agreement.csv")
S = json.load(open("results/final/summary.json"))
parse = lambda s: [float(x) for x in s.strip("[]").split(",")] if "," in s else [float(x) for x in s.strip("[]").split()]

def icc(X, kind):
    X = np.asarray(X, float); n, k = X.shape; gm = X.mean()
    msr = k*((X.mean(1)-gm)**2).sum()/(n-1); msc = n*((X.mean(0)-gm)**2).sum()/(k-1)
    mse = ((X-X.mean(1, keepdims=True)-X.mean(0, keepdims=True)+gm)**2).sum()/((n-1)*(k-1))
    return (msr-mse)/(msr+(k-1)*mse+k*(msc-mse)/n) if kind == "A1" else (msr-mse)/(msr+(k-1)*mse)

# retest spearman CI
def load(p):
    rows = []
    for f in glob.glob(p):
        for r in json.load(open(f)): rows.append({"study_id": r["study_id"], "v": sum(map(float, r["discern"][:15]))})
    return pd.DataFrame(rows)
rt = load("llm_full/out_retest/*.json").merge(load("llm_full/out/*.json"), on="study_id")
rng = np.random.default_rng(1); bs = []
for _ in range(2000):
    s = rt.iloc[rng.integers(0, len(rt), len(rt))]; bs.append(spearmanr(s.v_x, s.v_y)[0])
rt_ci = np.percentile(bs, [2.5, 97.5])

# ---- Figure 1: agreement, two panels ----
labs = ["Reviewer 1 vs Reviewer 2", "LLM vs Reviewer 1", "LLM vs Reviewer 2", "LLM vs mean of reviewers", "LLM run 1 vs run 2 (n = 40)"]
sp = list(pw.spearman) + [spearmanr(rt.v_x, rt.v_y)[0]]
sp_ci = [parse(x) for x in pw.spearman_ci] + [list(rt_ci)]
ia = list(pw.icc_absolute_A1) + [S["test_retest"]["llm_discern"]["icc_A1"]]
ia_ci = [parse(x) for x in pw.icc_A1_ci] + [S["test_retest"]["llm_discern"]["icc_A1_ci"]]
cols = [GRAY, BLUE, BLUE, ORANGE, ORANGE]
fig, axes = plt.subplots(1, 2, figsize=(9.2, 3.4), sharey=True)
for ax, vals, cis, title in [(axes[0], sp, sp_ci, "Ranking agreement (Spearman ρ)"), (axes[1], ia, ia_ci, "Absolute agreement (ICC 2,1)")]:
    y = np.arange(len(labs))[::-1]
    for yi, v, ci, c in zip(y, vals, cis, cols):
        ax.plot(ci, [yi, yi], color=c, lw=2, solid_capstyle="round")
        ax.scatter([v], [yi], s=46, color=c, zorder=3, edgecolor="white", linewidth=1.2)
        ax.text(ci[1] + 0.03 if ci[1] < 0.9 else ci[0] - 0.03, yi, f"{v:.2f}", va="center", ha="left" if ci[1] < 0.9 else "right", fontsize=9, color=INK)
    ax.axvline(vals[0], color=GRAY, lw=1, ls=(0, (3, 3)))
    ax.set_xlim(0, 1.05); ax.set_title(title, fontsize=10.5, color=INK, loc="left")
    ax.grid(axis="x", color=GRID, lw=0.8); ax.set_axisbelow(True)
axes[0].set_yticks(np.arange(len(labs))[::-1]); axes[0].set_yticklabels(labs, color=INK)
fig.text(0.01, 0.01, "DISCERN total (Q1–15), 150 pages; bars = 95% bootstrap CI; dashed line = reviewer-vs-reviewer agreement.", fontsize=8, color=MUTED)
fig.tight_layout(rect=(0, 0.04, 1, 1)); [fig.savefig(f"{OUT}/Figure1_agreement.{e}", dpi=300) for e in ("png", "svg")]

# ---- Figure 2: scatter LLM vs mean of reviewers ----
fig, ax = plt.subplots(figsize=(4.6, 4.3))
ax.scatter(d.llm_discern, d.mean_discern, s=22, color=BLUE, alpha=0.75, edgecolor="white", linewidth=0.6)
lim = [15, 75]; ax.plot(lim, lim, color=GRAY, lw=1, ls=(0, (3, 3)))
b, a = np.polyfit(d.llm_discern, d.mean_discern, 1); xs = np.array([d.llm_discern.min(), d.llm_discern.max()])
ax.plot(xs, a + b * xs, color=ORANGE, lw=2)
ax.text(62, 66, "identity", color=GRAY, fontsize=8.5); ax.text(xs[1] - 14, a + b * xs[1] + 2.2, "fitted line", color=ORANGE, fontsize=8.5)
ax.set_xlim(*lim); ax.set_ylim(*lim); ax.set_xlabel("LLM DISCERN total (Q1–15)"); ax.set_ylabel("Mean of two reviewers")
ax.grid(color=GRID, lw=0.8); ax.set_axisbelow(True)
ax.set_title(f"ρ = {pw.spearman[3]:.2f}; mean bias {pw.mean_diff[3]:+.1f} points", fontsize=10, color=INK, loc="left")
fig.tight_layout(); [fig.savefig(f"{OUT}/Figure2_llm_vs_reviewers.{e}", dpi=300) for e in ("png", "svg")]

# ---- Figure 3: by procedure, humans vs LLM ----
p = pd.read_csv("results/final/by_procedure_llm_vs_human.csv").set_index("procedure").sort_values("human_cci")
fig, axes = plt.subplots(1, 2, figsize=(9.2, 3.3), sharey=True)
for ax, hc, lc, title, xl in [(axes[0], "human_discern", "llm_discern", "DISCERN (Q1–15)", (35, 58)), (axes[1], "human_cci", "llm_cci", "CDC Clear Communication Index (%)", (55, 95))]:
    y = np.arange(len(p))
    for yi, (hv, lv) in enumerate(zip(p[hc], p[lc])):
        ax.plot([hv, lv], [yi, yi], color=GRID, lw=3, zorder=1)
    ax.scatter(p[hc], y, s=52, color=BLUE, zorder=3, edgecolor="white", linewidth=1.2, label="Human reviewers")
    ax.scatter(p[lc], y, s=52, color=ORANGE, zorder=3, edgecolor="white", linewidth=1.2, marker="D", label="LLM")
    ax.set_xlim(*xl); ax.set_title(title, fontsize=10.5, color=INK, loc="left"); ax.grid(axis="x", color=GRID, lw=0.8); ax.set_axisbelow(True)
axes[0].set_yticks(np.arange(len(p))); axes[0].set_yticklabels([f"{i} (n={n})" for i, n in zip(p.index, p.n)], color=INK)
axes[1].axvline(90, color=GRAY, lw=1, ls=(0, (3, 3))); axes[1].text(89.5, 0.3, "90% benchmark", fontsize=8, color=GRAY, ha="right")
fig.legend(*axes[1].get_legend_handles_labels(), frameon=False, loc="upper right", ncol=2, fontsize=9)
fig.tight_layout(rect=(0, 0, 1, 0.92)); [fig.savefig(f"{OUT}/Figure3_by_procedure.{e}", dpi=300) for e in ("png", "svg")]
print("ok", rt_ci)
```
