## Supplementary File S3: Analysis code and LLM outputs for "Can a Large Language Model Replace Human Reviewers in Grading Online Patient Education? A Validation Study Using GI Procedure Webpages": final_analysis.py

```
"""Final analysis: LLM rater (protocol v2) vs. human reviewers on the DDW 2026 cohort.
Outputs go to results/final/. Run after llm_full/out/*.json and llm_full/out_retest/*.json exist."""
import json, glob, os
import numpy as np, pandas as pd
from scipy.stats import spearmanr, mannwhitneyu, wilcoxon
from sklearn.metrics import cohen_kappa_score

OUT = "results/final"; os.makedirs(OUT, exist_ok=True)
rng = np.random.default_rng(2026)
CCI_ITEMS = [f"A{i}" for i in range(1, 12)] + ["B12", "B13", "B14", "C15", "C16", "C17", "D18", "D19", "D20"]

def icc(X, kind="A1"):
    """Shrout & Fleiss / McGraw & Wong ICCs on an n x k matrix (complete rows only).
    A1 = ICC(2,1) absolute agreement, single; C1 = ICC(3,1) consistency, single; Ak = ICC(2,k) absolute, average."""
    X = np.asarray(X, float); X = X[~np.isnan(X).any(1)]; n, k = X.shape; gm = X.mean()
    msr = k * ((X.mean(1) - gm) ** 2).sum() / (n - 1); msc = n * ((X.mean(0) - gm) ** 2).sum() / (k - 1)
    mse = ((X - X.mean(1, keepdims=True) - X.mean(0, keepdims=True) + gm) ** 2).sum() / ((n - 1) * (k - 1))
    return {"A1": (msr - mse) / (msr + (k - 1) * mse + k * (msc - mse) / n),
            "C1": (msr - mse) / (msr + (k - 1) * mse),
            "Ak": (msr - mse) / (msr + (msc - mse) / n)}[kind]

def boot(f, df, B=2000):
    v = []
    idx = np.arange(len(df))
    for _ in range(B):
        s = df.iloc[rng.choice(idx, len(idx), replace=True)]
        try: v.append(f(s))
        except Exception: pass
    return np.nanpercentile(v, [2.5, 97.5])

def cci_pct(items):
    pts = [v for v in items.values() if v != "NA" and v is not None]
    return 100 * sum(int(v) for v in pts) / len(pts) if pts else np.nan

def load_llm(pattern):
    rows = []
    for f in sorted(glob.glob(pattern)):
        for r in json.load(open(f)):
            d = list(map(float, r["discern"]))
            row = {"study_id": r["study_id"], "llm_discern": sum(d[:15]), "llm_q16": d[15], "llm_cci_pct": cci_pct(r["cci"])}
            row.update({f"llm_q{i+1}": d[i] for i in range(16)})
            row.update({f"llm_cci_{k}": r["cci"].get(k) for k in CCI_ITEMS})
            rows.append(row)
    return pd.DataFrame(rows).drop_duplicates("study_id")

# ---------- data ----------
m = pd.read_csv("data/gold_rater1.csv"); r2 = pd.read_csv("data/gold_rater2.csv")
h = m[["study_id", "procedure_query", "url", "in_published_cohort", "fres", "cci_pct", "discern_total", "discern_q16"] + [f"discern_q{i}" for i in range(1, 16)]].copy()
h["r2_discern"] = r2["discern_total"].values; h["r2_q16"] = r2["discern_q16"].values
for i in range(1, 16): h[f"r2_q{i}"] = r2[f"discern_q{i}"].values
h = h[h.in_published_cohort].rename(columns={"discern_total": "r1_discern", "discern_q16": "r1_q16"})
for i in range(1, 16): h = h.rename(columns={f"discern_q{i}": f"r1_q{i}"})
h["mean_discern"] = (h.r1_discern + h.r2_discern) / 2
h["procedure"] = (h.procedure_query.str.replace(" what to expect", "", regex=False)
                  .replace({"esophagogastroduodenoscopy": "EGD", "egd": "EGD", "endoscopic retrograde cholangiopancreatography": "ERCP", "ercp": "ERCP",
                            "colonoscopy": "Colonoscopy", "flexible sigmoidoscopy": "Flexible sigmoidoscopy",
                            "capsule endoscopy": "Capsule endoscopy", "esophageal manometry": "Esophageal manometry"}))
L = load_llm("llm_full/out/*.json"); RT = load_llm("llm_full/out_retest/*.json")
d = h.merge(L, on="study_id", how="inner")
summary = {"n_cohort": int(len(h)), "n_llm_scored": int(len(d)), "n_retest": int(len(RT))}

# ---------- selection check: pages with vs without text ----------
sel = h.assign(has_text=h.study_id.isin(L.study_id))
summary["selection"] = {c: {"with_text_mean": round(sel.loc[sel.has_text, c].mean(), 1), "missing_mean": round(sel.loc[~sel.has_text, c].mean(), 1),
                            "mannwhitney_p": round(mannwhitneyu(sel.loc[sel.has_text, c].dropna(), sel.loc[~sel.has_text, c].dropna())[1], 3)}
                        for c in ["mean_discern", "cci_pct", "fres"]}

# ---------- 1. DISCERN: pairwise agreement (Dr. Johnson's question) ----------
pairs = [("Reviewer 1 vs Reviewer 2", "r1_discern", "r2_discern"), ("LLM vs Reviewer 1", "llm_discern", "r1_discern"),
         ("LLM vs Reviewer 2", "llm_discern", "r2_discern"), ("LLM vs mean of reviewers", "llm_discern", "mean_discern")]
rows = []
for lab, a, b in pairs:
    X = d[[a, b]].values
    rows.append({"comparison": lab, "n": len(d),
                 "spearman": spearmanr(d[a], d[b])[0], "spearman_ci": boot(lambda s: spearmanr(s[a], s[b])[0], d),
                 "icc_consistency_C1": icc(X, "C1"), "icc_C1_ci": boot(lambda s: icc(s[[a, b]].values, "C1"), d),
                 "icc_absolute_A1": icc(X, "A1"), "icc_A1_ci": boot(lambda s: icc(s[[a, b]].values, "A1"), d),
                 "mean_diff": (d[a] - d[b]).mean(), "loa_low": (d[a] - d[b]).mean() - 1.96 * (d[a] - d[b]).std(),
                 "loa_high": (d[a] - d[b]).mean() + 1.96 * (d[a] - d[b]).std(), "mae": (d[a] - d[b]).abs().mean()})
pw = pd.DataFrame(rows); pw.to_csv(f"{OUT}/discern_pairwise_agreement.csv", index=False)

# Difference in Spearman: (LLM vs each reviewer, averaged) minus (reviewer vs reviewer), bootstrap
def dstat(s):
    llm = (spearmanr(s.llm_discern, s.r1_discern)[0] + spearmanr(s.llm_discern, s.r2_discern)[0]) / 2
    return llm - spearmanr(s.r1_discern, s.r2_discern)[0]
summary["spearman_llm_avg_minus_human_human"] = {"est": dstat(d), "ci": list(boot(dstat, d))}
def dstat_icc(s):
    llm = (icc(s[["llm_discern", "r1_discern"]].values, "C1") + icc(s[["llm_discern", "r2_discern"]].values, "C1")) / 2
    return llm - icc(s[["r1_discern", "r2_discern"]].values, "C1")
summary["iccC1_llm_avg_minus_human_human"] = {"est": dstat_icc(d), "ci": list(boot(dstat_icc, d))}
# Three-rater reliability: does adding/substituting the LLM change reliability of the averaged score?
summary["icc_Ak_two_humans"] = icc(d[["r1_discern", "r2_discern"]].values, "Ak")
summary["icc_Ak_llm_plus_r1"] = icc(d[["llm_discern", "r1_discern"]].values, "Ak")
summary["icc_Ak_llm_plus_r2"] = icc(d[["llm_discern", "r2_discern"]].values, "Ak")
summary["icc_C_k3_all_three"] = icc(d[["llm_discern", "r1_discern", "r2_discern"]].values, "C1")

# ---------- 2. Test-retest of the LLM ----------
rt = RT.merge(L, on="study_id", suffixes=("_t2", "_t1"))
tr = {"n": len(rt)}
for c in ["llm_discern", "llm_q16", "llm_cci_pct"]:
    X = rt[[c + "_t1", c + "_t2"]].values
    tr[c] = {"icc_A1": icc(X, "A1"), "icc_A1_ci": list(boot(lambda s: icc(s[[c + "_t1", c + "_t2"]].values, "A1"), rt)),
             "spearman": spearmanr(X[:, 0], X[:, 1])[0], "mean_abs_diff": np.abs(X[:, 0] - X[:, 1]).mean(),
             "exact_same": float((X[:, 0] == X[:, 1]).mean())}
# Human comparison on the same 40 pages
hh = h[h.study_id.isin(rt.study_id)]
tr["humans_same_pages"] = {"icc_A1": icc(hh[["r1_discern", "r2_discern"]].values, "A1"),
                           "spearman": spearmanr(hh.r1_discern, hh.r2_discern)[0],
                           "mean_abs_diff": (hh.r1_discern - hh.r2_discern).abs().mean()}
summary["test_retest"] = tr

# ---------- 3. Calibration (split-sample, 500 random halves) ----------
cal = []
for _ in range(500):
    tr_idx = rng.random(len(d)) < 0.5
    a, b = d[tr_idx], d[~tr_idx]
    slope, intercept = np.polyfit(a.llm_discern, a.mean_discern, 1)
    shift = (a.mean_discern - a.llm_discern).mean()
    for name, pred in [("raw", b.llm_discern), ("mean_shift", b.llm_discern + shift), ("linear", intercept + slope * b.llm_discern)]:
        cal.append({"method": name, "mae": np.abs(pred - b.mean_discern).mean(), "bias": (pred - b.mean_discern).mean(),
                    "icc_A1": icc(np.c_[pred, b.mean_discern], "A1")})
cal = pd.DataFrame(cal).groupby("method").agg(["mean", lambda x: np.percentile(x, 2.5), lambda x: np.percentile(x, 97.5)]).round(3)
cal.to_csv(f"{OUT}/calibration_split_sample.csv")
human_mae_r1 = (d.r1_discern - d.mean_discern).abs().mean()  # for context: a single reviewer's distance from the mean
summary["single_reviewer_mae_from_mean"] = {"r1": human_mae_r1, "r2": (d.r2_discern - d.mean_discern).abs().mean()}

# ---------- 4. DISCERN items ----------
it = []
for i in range(1, 16):
    a, b1, b2 = d[f"llm_q{i}"], d[f"r1_q{i}"], d[f"r2_q{i}"]
    mn = (b1 + b2) / 2
    it.append({"item": f"Q{i}", "llm_mean": a.mean(), "r1_mean": b1.mean(), "r2_mean": b2.mean(),
               "spearman_llm_vs_mean": spearmanr(a, mn)[0], "spearman_r1_vs_r2": spearmanr(b1, b2)[0],
               "mad_llm_vs_mean": (a - mn).abs().mean(), "mad_r1_vs_r2": (b1 - b2).abs().mean()})
pd.DataFrame(it).round(2).to_csv(f"{OUT}/discern_items.csv", index=False)

# ---------- 5. CDC CCI ----------
c = d[d.cci_pct.notna() & d.llm_cci_pct.notna()]
summary["cci"] = {"n": len(c), "spearman": spearmanr(c.llm_cci_pct, c.cci_pct)[0], "spearman_ci": list(boot(lambda s: spearmanr(s.llm_cci_pct, s.cci_pct)[0], c)),
                  "icc_A1": icc(c[["llm_cci_pct", "cci_pct"]].values, "A1"), "icc_C1": icc(c[["llm_cci_pct", "cci_pct"]].values, "C1"),
                  "mean_human": c.cci_pct.mean(), "mean_llm": c.llm_cci_pct.mean(),
                  "pass90_human": float((c.cci_pct >= 90).mean()), "pass90_llm": float((c.llm_cci_pct >= 90).mean()),
                  "kappa_pass90": cohen_kappa_score(c.cci_pct >= 90, c.llm_cci_pct >= 90)}

# ---------- 6. Does the LLM reproduce the abstract's procedure-level conclusions? ----------
proc = d.groupby("procedure").agg(n=("study_id", "size"), human_discern=("mean_discern", "mean"), llm_discern=("llm_discern", "mean"),
                                  human_cci=("cci_pct", "mean"), llm_cci=("llm_cci_pct", "mean")).round(1)
proc.to_csv(f"{OUT}/by_procedure_llm_vs_human.csv")
summary["procedure_rank_spearman"] = {"discern": spearmanr(proc.human_discern, proc.llm_discern)[0], "cci": spearmanr(proc.human_cci, proc.llm_cci)[0]}

# ---------- 7. Automated readability on all pages with text ----------
import textstat
def fre(sid):
    p = f"data/pages/text/{sid}.txt"
    if not os.path.exists(p):
        import trafilatura; t = trafilatura.extract(open(f"data/pages/raw_browser/{sid}.html", errors="ignore").read()) or ""
    else: t = open(p, errors="ignore").read()
    return textstat.flesch_reading_ease(t)
d["auto_fre"] = d.study_id.map(fre)
summary["readability"] = {"n": len(d), "spearman_auto_vs_manual_fre": spearmanr(d.auto_fre, d.fres)[0],
                          "spearman_ci": list(boot(lambda s: spearmanr(s.auto_fre, s.fres)[0], d)),
                          "mean_manual": d.fres.mean(), "mean_auto": d.auto_fre.mean(),
                          "pct_ge80_manual": float((d.fres >= 80).mean()), "pct_ge80_auto": float((d.auto_fre >= 80).mean()),
                          "corr_auto_fre_vs_human_cci": spearmanr(d.auto_fre, d.cci_pct)[0],
                          "corr_auto_fre_vs_llm_cci": spearmanr(d.auto_fre, d.llm_cci_pct)[0]}

d.to_csv(f"{OUT}/analysis_table_final.csv", index=False)
def clean(o):
    if isinstance(o, dict): return {k: clean(v) for k, v in o.items()}
    if isinstance(o, (list, tuple, np.ndarray)): return [clean(v) for v in o]
    if isinstance(o, (np.floating, float)): return round(float(o), 3)
    if isinstance(o, np.integer): return int(o)
    return o
json.dump(clean(summary), open(f"{OUT}/summary.json", "w"), indent=1)
print(pw.round(3).to_string(index=False)); print(json.dumps(clean(summary), indent=1)); print(cal); print(proc)
```
