## Supplementary File S3: Analysis code and LLM outputs for "Can a Large Language Model Replace Human Reviewers in Grading Online Patient Education? A Validation Study Using GI Procedure Webpages": llm_pilot_eval.py

```
"""Compare blinded LLM DISCERN ratings with both human raters on the 30-page pilot."""
import json, glob, pandas as pd, numpy as np
from scipy.stats import spearmanr
import importlib.util, sys
def icc21(x, y):
    X = np.c_[x, y]; X = X[~np.isnan(X).any(1)]; n, k = X.shape; gm = X.mean()
    msr = k*((X.mean(1)-gm)**2).sum()/(n-1); msc = n*((X.mean(0)-gm)**2).sum()/(k-1)
    sse = ((X-X.mean(1,keepdims=True)-X.mean(0,keepdims=True)+gm)**2).sum(); mse = sse/((n-1)*(k-1))
    return (msr-mse)/(msr+(k-1)*mse+k*(msc-mse)/n)
L = pd.DataFrame(sum([json.load(open(f)) for f in sorted(glob.glob("llm_pilot/out_batch*.json"))], []))
L["llm_discern"] = L[[f"q{i}" for i in range(1, 16)]].sum(1); L["llm_q16"] = L.q16
L["llm_mdiscern"] = L[[f"m{i}" for i in range(1, 6)]].sum(1)
m = pd.read_csv("data/gold_rater1.csv"); r2 = pd.read_csv("data/gold_rater2.csv")
h = pd.DataFrame({"study_id": m.study_id, "r1_discern": m.discern_total, "r2_discern": r2.discern_total,
                  "r1_q16": m.discern_q16, "r2_q16": r2.discern_q16, "r1_mdiscern": m.mdiscern_total, "r2_mdiscern": r2.mdiscern_total})
h = h[m.in_published_cohort.values]  # restrict to DDW 2026 published cohort
d = L.merge(h, on="study_id"); d["mean_discern"] = d[["r1_discern", "r2_discern"]].mean(1)
print("n =", len(d))
rows = []
for lab, a, b in [("Rater 1 vs Rater 2", "r1_discern", "r2_discern"), ("LLM vs Rater 1", "llm_discern", "r1_discern"),
                  ("LLM vs Rater 2", "llm_discern", "r2_discern"), ("LLM vs mean of raters", "llm_discern", "mean_discern"),
                  ("Q16 overall: R1 vs R2", "r1_q16", "r2_q16"), ("Q16 overall: LLM vs R1", "llm_q16", "r1_q16"), ("Q16 overall: LLM vs R2", "llm_q16", "r2_q16"),
                  ("Mod. DISCERN: R1 vs R2", "r1_mdiscern", "r2_mdiscern"), ("Mod. DISCERN: LLM vs R1", "llm_mdiscern", "r1_mdiscern"), ("Mod. DISCERN: LLM vs R2", "llm_mdiscern", "r2_mdiscern")]:
    rows.append({"comparison": lab, "spearman": spearmanr(d[a], d[b])[0], "icc21": icc21(d[a].values, d[b].values),
                 "mean_diff": (d[a]-d[b]).mean(), "mae": (d[a]-d[b]).abs().mean()})
res = pd.DataFrame(rows).round(3); print(res.to_string(index=False)); res.to_csv("results/llm_pilot_agreement.csv", index=False)
print(d[["llm_discern","r1_discern","r2_discern"]].describe().round(1))
# item-level mean absolute difference vs each rater
mi = pd.read_csv("data/gold_rater1.csv").set_index("study_id"); ri = pd.read_csv("data/gold_rater2.csv").set_index("study_id")
it = []
for i in range(1, 17):
    l = d.set_index("study_id")[f"q{i}"]; a = mi.loc[l.index, f"discern_q{i}"]; b = ri.loc[l.index, f"discern_q{i}"]
    it.append({"item": f"Q{i}", "llm_mean": l.mean(), "r1_mean": a.mean(), "r2_mean": b.mean(),
               "mad_llm_r1": (l-a).abs().mean(), "mad_llm_r2": (l-b).abs().mean(), "mad_r1_r2": (a-b).abs().mean()})
it = pd.DataFrame(it).round(2); print(it.to_string(index=False)); it.to_csv("results/llm_pilot_items.csv", index=False)
d.to_csv("results/llm_pilot_scores.csv", index=False)
```
