## Supplementary File S3: Analysis code and LLM outputs for "Can a Large Language Model Replace Human Reviewers in Grading Online Patient Education? A Validation Study Using GI Procedure Webpages": model_cv.py

```
"""Cross-validated prediction of manual scores from text features; compare with inter-rater agreement."""
import pandas as pd, numpy as np, warnings
from scipy.stats import spearmanr
from sklearn.model_selection import RepeatedKFold, cross_val_predict, KFold
from sklearn.pipeline import make_pipeline
from sklearn.preprocessing import StandardScaler
from sklearn.linear_model import RidgeCV, LogisticRegressionCV
from sklearn.ensemble import RandomForestRegressor, RandomForestClassifier
from sklearn.metrics import roc_auc_score, mean_absolute_error
warnings.filterwarnings("ignore")

def icc21(x, y):
    X = np.c_[x, y]; X = X[~np.isnan(X).any(1)]; n, k = X.shape; gm = X.mean()
    msr = k * ((X.mean(1) - gm) ** 2).sum() / (n - 1); msc = n * ((X.mean(0) - gm) ** 2).sum() / (k - 1)
    sse = ((X - X.mean(1, keepdims=True) - X.mean(0, keepdims=True) + gm) ** 2).sum(); mse = sse / ((n - 1) * (k - 1))
    return (msr - mse) / (msr + (k - 1) * mse + k * (msc - mse) / n)

m = pd.read_csv("data/gold_rater1.csv"); r2 = pd.read_csv("data/gold_rater2.csv")
F = pd.read_csv("data/features.csv")
m["discern_r2"] = r2["discern_total"]; m["q16_r2"] = r2["discern_q16"]; m["mdiscern_r2"] = r2["mdiscern_total"]
m["discern_mean"] = m[["discern_total", "discern_r2"]].mean(axis=1, skipna=False)
d = m[m.in_published_cohort].merge(F, on="study_id", suffixes=("_manual", ""))  # DDW 2026 published cohort (n=213)
X_cols = [c for c in F.columns if c != "study_id"]

def cv_reg(y_col, seeds=10):
    s = d[d[y_col].notna()]; X, y = s[X_cols].values, s[y_col].values
    out = {"target": y_col, "n": len(s)}
    for name, mdl in {"ridge": make_pipeline(StandardScaler(), RidgeCV(alphas=np.logspace(-2, 3, 30))),
                      "forest": RandomForestRegressor(400, min_samples_leaf=3, random_state=0, n_jobs=-1)}.items():
        rhos, maes = [], []
        for sd in range(seeds):
            p = cross_val_predict(mdl, X, y, cv=KFold(5, shuffle=True, random_state=sd))
            rhos.append(spearmanr(y, p)[0]); maes.append(mean_absolute_error(y, p))
        out[f"{name}_spearman"] = np.mean(rhos); out[f"{name}_mae"] = np.mean(maes)
    out["mae_predict_mean"] = np.mean(np.abs(y - y.mean()))
    return out, s

rows = []
for t in ["discern_mean", "discern_total", "discern_r2", "discern_q16", "mdiscern_total", "cci_pct", "fres_manual", "fkgl_manual"]:
    o, s = cv_reg(t)
    if t in ("discern_total", "discern_mean"):
        both = s[s.discern_r2.notna()]
        o["human_icc_same_pages"] = icc21(both.discern_total.values, both.discern_r2.values)
        o["human_spearman_same_pages"] = spearmanr(both.discern_total, both.discern_r2)[0]
    if t == "discern_q16":
        both = s[s.q16_r2.notna()]
        o["human_spearman_same_pages"] = spearmanr(both.discern_q16, both.q16_r2)[0]
    if t == "mdiscern_total":
        both = s[s.mdiscern_r2.notna()]
        o["human_spearman_same_pages"] = spearmanr(both.mdiscern_total, both.mdiscern_r2)[0]
    rows.append(o)
res = pd.DataFrame(rows).round(3); print(res.to_string(index=False)); res.to_csv("results/model_cv_continuous.csv", index=False)

# Binary items: modified DISCERN items + CCI pass
items = {f"mdiscern_q{i}": n for i, n in enumerate(["aims clear/achieved", "reliable sources", "balanced/unbiased", "additional sources", "uncertainty"], 1)}
items["cci_pass_90"] = "CCI >= 90%"
brows = []
for c, lab in items.items():
    s = d[d[c].notna()]; y = s[c].astype(int).values
    if y.min() == y.max(): continue
    aucs = []
    for sd in range(10):
        p = cross_val_predict(make_pipeline(StandardScaler(), LogisticRegressionCV(Cs=10, max_iter=2000)),
                              s[X_cols].values, y, cv=KFold(5, shuffle=True, random_state=sd), method="predict_proba")[:, 1]
        aucs.append(roc_auc_score(y, p))
    brows.append({"item": lab, "n": len(s), "prevalence": y.mean(), "cv_auc": np.mean(aucs)})
b = pd.DataFrame(brows).round(3); print(b.to_string(index=False)); b.to_csv("results/model_cv_items.csv", index=False)

# Feature importance for DISCERN (mean of raters; forest, full fit) + univariate Spearman
s = d[d.discern_mean.notna()]
rf = RandomForestRegressor(600, min_samples_leaf=3, random_state=0, n_jobs=-1).fit(s[X_cols], s.discern_mean)
imp = pd.DataFrame({"feature": X_cols, "rf_importance": rf.feature_importances_,
                    "spearman_with_discern": [spearmanr(s[c], s.discern_mean)[0] for c in X_cols]}).sort_values("rf_importance", ascending=False)
imp.round(3).to_csv("results/feature_importance_discern.csv", index=False); print(imp.head(12).round(3).to_string(index=False))
d.to_csv("results/analysis_table.csv", index=False)
```
