## Supplementary File S3: Analysis code and LLM outputs for "Can a Large Language Model Replace Human Reviewers in Grading Online Patient Education? A Validation Study Using GI Procedure Webpages": parse_gold.py

```
"""Parse the manual-scoring workbook into tidy CSVs (one row per webpage)."""
import sys, re
import pandas as pd

SRC = sys.argv[1]
x = pd.ExcelFile(SRC)

def tidy(sheet, idcol, urlcol, cols):
    d = x.parse(sheet, header=None).iloc[1:]
    rows, proc = [], None
    for _, r in d.iterrows():
        a = r.iloc[0]
        if isinstance(a, str) and a.strip().lower().startswith("number"):
            continue
        if isinstance(a, str) and not re.fullmatch(r"\s*\d+\s*", a):
            proc = a.replace('"', '').strip()
            continue
        if pd.isna(a):
            continue
        rec = {"procedure_query": proc, "number": int(a)}
        if idcol is not None: rec["study_id"] = r.iloc[idcol]
        rec["url"] = r.iloc[urlcol]
        for name, c in cols.items():
            rec[name] = r.iloc[c]
        rows.append(rec)
    return pd.DataFrame(rows)

disc = {f"discern_q{i+1}": c for i, c in enumerate(list(range(19, 27)) + list(range(28, 35)) + [36])}
mdisc = {f"mdiscern_q{i+1}": c for i, c in enumerate(range(40, 45))}
main_cols = {"random_order": 2, "fkgl": 5, "fres": 6, "reading_level": 7, "pmose": 9,
             "cci_a": 12, "cci_b": 13, "cci_c": 14, "cci_d": 15,
             **disc, "discern_sum_sheet": 37, **mdisc, "mdiscern_sum_sheet": 45}
m = tidy("Data Collection sheet ", 1, 3, main_cols)

disc2 = {f"discern_q{i+1}": c for i, c in enumerate(list(range(5, 13)) + list(range(14, 21)) + [22])}
mdisc2 = {f"mdiscern_q{i+1}": c for i, c in enumerate(range(26, 31))}
r2 = tidy("DISCERN PERSON 2 ", None, 1, {**disc2, "discern_sum_sheet": 23, **mdisc2, "mdiscern_sum_sheet": 31})

for df in (m, r2):
    for c in df.columns:
        if c.startswith(("discern", "mdiscern", "fkgl", "fres", "cci", "pmose")):
            df[c] = pd.to_numeric(df[c], errors="coerce")
    q = [f"discern_q{i}" for i in range(1, 16)]  # standard DISCERN total = Q1-15 (range 15-75); Q16 overall kept separate
    df["discern_total"] = df[q].sum(axis=1, min_count=15)
    df["discern_n_items"] = df[q].notna().sum(axis=1)
    mq = [f"mdiscern_q{i}" for i in range(1, 6)]
    df["mdiscern_total"] = df[mq].sum(axis=1, min_count=5)

# CDC CCI: Part A core = 11 items, Parts B/C/D = 3 items each (blank = not applicable)
maxpts = {"cci_a": 11, "cci_b": 3, "cci_c": 3, "cci_d": 3}
earned = m[list(maxpts)].sum(axis=1, min_count=1)
possible = sum(m[c].notna() * mx for c, mx in maxpts.items())
m["cci_pct"] = (100 * earned / possible.replace(0, float("nan"))).round(1)
m["cci_pass_90"] = (m["cci_pct"] >= 90).where(m["cci_pct"].notna())
m["url"] = m["url"].astype(str).str.strip(); r2["url"] = r2["url"].astype(str).str.strip()
m["dup_url"] = m["url"].duplicated(keep=False)
m.to_csv("data/gold_rater1.csv", index=False)
r2.insert(0, "study_id", m["study_id"].values)  # same row order as rater-1 sheet
r2.to_csv("data/gold_rater2.csv", index=False)
print(m.shape, r2.shape)
```
