## Supplementary File S3: Analysis code and LLM outputs for "Can a Large Language Model Replace Human Reviewers in Grading Online Patient Education? A Validation Study Using GI Procedure Webpages": prepare_llm_inputs.py

```
"""Build the rating packet given to the LLM for each cohort page (protocol v2).
Packet = main text (trafilatura, markdown with headings/lists) + a metadata block parsed from the full HTML,
so information that main-content extraction drops (review dates, authors/reviewers, reference lists,
images, contact/support links) is still visible to the rater."""
import os, re, sys, json
import pandas as pd, trafilatura
from bs4 import BeautifulSoup

DATE_RX = re.compile(r"((last\s+(medically\s+)?(reviewed|updated|modified|revised)|reviewed\s+(on|by)|updated\s+(on)?|published( on)?|date of (publication|review)|copyright|©)[^\n]{0,80})", re.I)
WHO_RX = re.compile(r"((medically\s+)?reviewed\s+by[^\n]{0,100}|written\s+by[^\n]{0,80}|author[s]?:[^\n]{0,80}|by\s+[A-Z][a-z]+\s+[A-Z][a-z]+,?\s+(MD|DO|RN|PhD|MBBS|FACG)[^\n]{0,40})", re.I)
REF_HEAD = re.compile(r"^\s*(references|sources|bibliography|citations|further reading|resources|more information|learn more)\s*$", re.I)

def raw_path(sid):
    for p in (f"data/pages/raw_browser/{sid}.html", f"data/pages/raw/{sid}.html", f"data/pages/raw/{sid}.pdf"):
        if os.path.exists(p): return p
    return None

def packet(sid):
    p = raw_path(sid)
    if p is None: return None
    if p.endswith(".pdf"):
        main = open(f"data/pages/text/{sid}.txt", errors="ignore").read(); full = main; soup = None
    else:
        html = open(p, errors="ignore").read()
        main = trafilatura.extract(html, output_format="markdown", include_tables=True, include_formatting=True) or ""
        soup = BeautifulSoup(html, "html.parser")
        for t in soup(["script", "style", "noscript"]): t.decompose()
        full = soup.get_text("\n")
    lines = [l.strip() for l in full.split("\n") if l.strip()]
    dates = sorted({m.group(0).strip()[:100] for m in DATE_RX.finditer("\n".join(lines))})[:8]
    who = sorted({m.group(0).strip()[:120] for m in WHO_RX.finditer("\n".join(lines))})[:6]
    refs = []
    for i, l in enumerate(lines):
        if REF_HEAD.match(l):
            refs = lines[i:i + 12]; break
    meta = {"title": (soup.title.get_text(strip=True) if soup and soup.title else ""),
            "is_pdf": p.endswith(".pdf"),
            "n_images_in_main": len((soup.find("main") or soup.find("article") or soup).find_all("img")) if soup else None,
            "dates_found_anywhere_on_page": dates, "authorship_or_review_lines": who,
            "reference_or_resource_section_excerpt": refs}
    words = main.split()
    if len(words) > 3500: main = " ".join(words[:3500]) + "\n[...truncated...]"
    return "## PAGE METADATA (parsed from the full page, including header/footer)\n" + json.dumps(meta, indent=1, ensure_ascii=False) + \
           "\n\n## MAIN TEXT (markdown; headings and lists preserved)\n" + main

if __name__ == "__main__":
    m = pd.read_csv("data/gold_rater1.csv")
    log = pd.read_csv("data/pages/scrape_log.csv")
    have = set(log.loc[log.n_words >= 150, "study_id"]) | {os.path.basename(f)[:-5] for f in os.listdir("data/pages/raw_browser")}
    ids = [s for s in m.loc[m.in_published_cohort, "study_id"] if s in have]
    os.makedirs("llm_full/packets", exist_ok=True)
    n = 0
    for s in ids:
        pk = packet(s)
        if pk and len(pk.split()) > 120:
            open(f"llm_full/packets/{s}.md", "w").write(pk); n += 1
    print("packets:", n)
```
