## Supplementary File S3: Analysis code and LLM outputs for "Can a Large Language Model Replace Human Reviewers in Grading Online Patient Education? A Validation Study Using GI Procedure Webpages": reproduce_abstract.py

```
"""Reproduce the DDW 2026 abstract's descriptive results from the cleaned data (validation of the gold standard)."""
import pandas as pd, numpy as np
from scipy.stats import spearmanr, pearsonr
m = pd.read_csv("data/gold_rater1.csv"); r = pd.read_csv("data/gold_rater2.csv")
for c in ["discern_total", "discern_q16"]: m["r2_" + c] = r[c]
s = m[m.in_published_cohort].copy()
s["procedure"] = (s.procedure_query.str.replace(" what to expect", "", regex=False)
                  .replace({"esophagogastroduodenoscopy": "egd", "endoscopic retrograde cholangiopancreatography": "ercp"}))
s["discern_mean"] = (s.discern_total + s.r2_discern_total) / 2
def icc(X, kind):
    n, k = X.shape; gm = X.mean()
    msr = k*((X.mean(1)-gm)**2).sum()/(n-1); msc = n*((X.mean(0)-gm)**2).sum()/(k-1)
    mse = ((X-X.mean(1, keepdims=True)-X.mean(0, keepdims=True)+gm)**2).sum()/((n-1)*(k-1))
    return (msr-mse)/(msr+(k-1)*mse+k*(msc-mse)/n) if kind == "single" else (msr-mse)/(msr+(msc-mse)/n)
X = s[["discern_total", "r2_discern_total"]].values
rows = [("n pages", len(s), "213"),
        ("Flesch Reading Ease, procedure means (min–max)", f"{s.groupby('procedure').fres.mean().min():.1f}–{s.groupby('procedure').fres.mean().max():.1f}", "44.7–53.3"),
        ("% pages with FRE ≥ 80 (≈6th grade)", f"{100*(s.fres>=80).mean():.1f}%", "1%"),
        ("CDC CCI, procedure means (min–max)", f"{s.groupby('procedure').cci_pct.mean().min():.0f}–{s.groupby('procedure').cci_pct.mean().max():.0f}%", "62–84%"),
        ("% pages with CDC CCI ≥ 90%", f"{100*(s.cci_pct>=90).mean():.1f}%", "25%"),
        ("DISCERN (mean of raters, Q1–15), procedure means", f"{s.groupby('procedure').discern_mean.mean().min():.1f}–{s.groupby('procedure').discern_mean.mean().max():.1f}", "50.3–54.9"),
        ("FK vs CDC, Spearman", f"{spearmanr(s.fres, s.cci_pct)[0]:.2f}", "0.42"),
        ("FK vs DISCERN, Spearman (p)", f"{spearmanr(s.fres, s.discern_mean)[0]:.2f} (p={spearmanr(s.fres, s.discern_mean)[1]:.3f})", "0.14 (p=0.04)"),
        ("CDC vs DISCERN, Spearman", f"{spearmanr(s.cci_pct, s.discern_mean)[0]:.2f}", "0.27"),
        ("DISCERN inter-rater ICC, single rater (2,1)", f"{icc(X,'single'):.2f}", "—"),
        ("DISCERN inter-rater ICC, mean of 2 raters (2,k)", f"{icc(X,'avg'):.2f}", "“moderate”"),
        ("Rater 1 – rater 2 mean difference", f"{(X[:,0]-X[:,1]).mean():.1f} points", "“small”")]
out = pd.DataFrame(rows, columns=["statistic", "this_reanalysis", "abstract"]); print(out.to_string(index=False))
out.to_csv("results/reproduce_abstract.csv", index=False)
print(s.groupby("procedure")[["fres", "cci_pct", "discern_mean"]].mean().round(1))
```
