## Supplementary File S3: Analysis code and LLM outputs for "Can a Large Language Model Replace Human Reviewers in Grading Online Patient Education? A Validation Study Using GI Procedure Webpages": scrape.py

```
"""Fetch each gold-standard URL, save raw HTML/PDF and extracted main text."""
import sys, os, json, time, hashlib
import pandas as pd, requests, trafilatura
from concurrent.futures import ThreadPoolExecutor

UA = ("Mozilla/5.0 (Macintosh; Intel Mac OS X 10_15_7) AppleWebKit/537.36 "
      "(KHTML, like Gecko) Chrome/130.0 Safari/537.36")
gold = pd.read_csv(sys.argv[1]); out = sys.argv[2]
os.makedirs(f"{out}/raw", exist_ok=True); os.makedirs(f"{out}/text", exist_ok=True)

def pdf_text(b):
    import io
    from pypdf import PdfReader
    return "\n".join((p.extract_text() or "") for p in PdfReader(io.BytesIO(b)).pages)

def fetch(row):
    sid, url = row.study_id, row.url
    rec = {"study_id": sid, "url": url}
    try:
        r = requests.get(url, headers={"User-Agent": UA, "Accept-Language": "en-US"}, timeout=25)
        rec.update(status=r.status_code, ctype=r.headers.get("content-type", ""), final_url=r.url)
        if r.status_code == 200:
            if "pdf" in rec["ctype"] or url.lower().endswith(".pdf"):
                open(f"{out}/raw/{sid}.pdf", "wb").write(r.content); txt = pdf_text(r.content)
            else:
                open(f"{out}/raw/{sid}.html", "w").write(r.text)
                txt = trafilatura.extract(r.text, include_tables=True, include_comments=False) or ""
            open(f"{out}/text/{sid}.txt", "w").write(txt)
            rec["n_words"] = len(txt.split())
    except Exception as e:
        rec["error"] = f"{type(e).__name__}: {str(e)[:120]}"
    return rec

with ThreadPoolExecutor(8) as ex:
    recs = list(ex.map(fetch, gold.itertuples()))
log = pd.DataFrame(recs); log.to_csv(f"{out}/scrape_log.csv", index=False)
print(log.status.value_counts(dropna=False)); print("usable (>=150 words):", (log.n_words >= 150).sum())
```
