## Supplementary File S3: Analysis code and LLM outputs for "Can a Large Language Model Replace Human Reviewers in Grading Online Patient Education? A Validation Study Using GI Procedure Webpages": sensitivity_rater_pairs.py

```
"""Sensitivity analysis: DISCERN reviewer pairs differed by search type (procedure-name pages vs 'what to expect' pages).
Reports one-way ICC(1,1) (appropriate when raters vary across pages) and agreement within each rater-pair subgroup."""
import pandas as pd, numpy as np
from scipy.stats import spearmanr
def icc1(X):
    X = np.asarray(X, float); n, k = X.shape; gm = X.mean()
    msb = k * ((X.mean(1) - gm) ** 2).sum() / (n - 1); msw = ((X - X.mean(1, keepdims=True)) ** 2).sum() / (n * (k - 1))
    return (msb - msw) / (msb + (k - 1) * msw), (msb - msw) / msb
m = pd.read_csv("data/gold_rater1.csv"); r = pd.read_csv("data/gold_rater2.csv"); k = m.in_published_cohort
d = pd.read_csv("results/final/analysis_table_final.csv")
rows = [{"set": "full cohort (213)", "icc1_single": icc1(np.c_[m.discern_total[k], r.discern_total[k]])[0], "icc1_mean_of_2": icc1(np.c_[m.discern_total[k], r.discern_total[k]])[1]},
        {"set": "analysis set (150)", "icc1_single": icc1(d[["r1_discern", "r2_discern"]].values)[0], "icc1_mean_of_2": icc1(d[["r1_discern", "r2_discern"]].values)[1],
         "icc1_llm_vs_mean": icc1(d[["llm_discern", "mean_discern"]].values)[0]}]
d["search_type"] = np.where(d.procedure_query.str.contains("what to expect"), "what to expect", "procedure name")
for st, g in d.groupby("search_type"):
    rows.append({"set": f"{st} pages ({len(g)})", "icc1_single": icc1(g[["r1_discern", "r2_discern"]].values)[0],
                 "rho_reviewer_vs_reviewer": spearmanr(g.r1_discern, g.r2_discern)[0], "rho_llm_vs_r1": spearmanr(g.llm_discern, g.r1_discern)[0],
                 "rho_llm_vs_r2": spearmanr(g.llm_discern, g.r2_discern)[0], "rho_llm_vs_mean": spearmanr(g.llm_discern, g.mean_discern)[0]})
out = pd.DataFrame(rows).round(2); out.to_csv("results/final/sensitivity_rater_pairs.csv", index=False); print(out.to_string(index=False))
```
